# Clinical Genetic Testing in Parkinson’s Disease: Update from 34,575 PD GENEration Participants

**DOI:** 10.64898/2026.12.14.26370271

**Authors:** Allison A. Dilliott, Kamalini Ghosh Galvelis, Lark Caboy, Megan Dini, Nicola Bothwick, Rebeca De León, Sarah Osborne, Maximilian G. Thom, Ignacio Azcarate, Anny Coral-Zambrano, Kirby Doshier, Megan Finke, Melissa Nicewaner, Joshua Ruffner, Addison Yake, Lola Cook, Tatiana Foroud, Anne Hall, Laura Heathers, Sarah Woody Lawrence, Karen Marder, Ignacio Mata, Niccolò E. Mencacci, Anna Naito, Martha Nance, John Poma, Ruth B. Schneider, Michael A. Schwarzschild, Tanya Simuni, Jennifer Verbrugge, Anne-Marie Wills, Yun Lu, Deion Anunciacion, Erica Trinh, Geetu Vij, Hanlin Gao, Cornelis Blauwendraat, Andrew B. Singleton, James C. Beck, Roy N. Alcalay, The Parkinson’s Foundation PD GENEration Study

**Author notes:** Co-corresponding Authors: Allison A. Dilliott, PhD, Roy N. Alcalay, MD, MS.

## Abstract

**Objectives:** Despite significant advances, the genetics of Parkinson’s disease (PD) remain incompletely characterized due to a historical focus on select genes, variants, or populations. PD GENEration is an international study providing genetic testing and counseling to people with PD (PwP) at no cost to advance genetic discovery and facilitate precision medicine trial enrollment. Here, we characterize genetic findings from the expanded international cohort.

**Methods:** PwP enrolled in PD GENEration underwent clinical exome or whole genome sequencing at a clinically certified laboratory with variants curated for seven PD-related genes (*LRRK2*, *GBA1*, *PRKN*, *SNCA*, *PINK1*, *PARK7*, and *VPS35*). Pathogenic, likely pathogenic, or risk factor variants were reported to participants.

**Results:** Among 34,575 PwP who completed testing, 12.2% carried at least one variant of appropriate zygosity to be disease-causing or PD-relevant based on gene-specific inheritance patterns. The most frequently identified variants were in *GBA1* and *LRRK2*, with positivity rates of 9.3% and 2.3%, respectively. Despite expanded international recruitment and increased inclusion of underrepresented populations, gene positivity rates remained relatively consistent with our previous report. Importantly, our findings underscore the importance of diverse enrollment, as restricting *LRRK2* assessment to selected populations, such as Ashkenazi Jewish and Basque PwP, would have missed 52.1% of identified variant carriers.

**Interpretation:** This represents the largest report of clinical genetic testing and return of results in PD to date. Findings demonstrate the importance of comprehensive testing to characterize PD genetic prevalence and supporting equitable access to genetic testing to facilitate precision medicine trials across populations.

## Introduction

Within the last decade, investigations of the genetics of Parkinson’s disease (PD) have profoundly shifted, such that current efforts have moved towards the creation of large, international PD cohorts^1, 2^. Similarly, PD genetic studies have evolved from simply descriptive efforts to interventional precision medicine trials targeting *LRRK2* and glucocerebrosidase pathways^3–7^. In this context, the Parkinson’s Foundation launched PD GENEration (NCT04057794, NCT04994015) in 2019. PD GENEration is an international, observational, clinical research study that offers genetic testing and counseling to people living with PD (PwP), at no cost in partnership with Aligning Science Across Parkinson’s (ASAP) through the Global Parkinson’s Genetics Program (GP2) to advance research, accelerate precision medicine trials, and empower PwP with their own genetic information^8, 9^. The study was designed on the premise that reducing barriers to testing would encourage participants to receive their genetic data and consider enrolling in precision medicine trials.

Despite the expansion of large-scale genetic studies, the genetic landscape of PD remains incompletely characterized. Historically, studies have focused on select genes, variants, or populations, which may have resulted in biased estimates of genetic variant prevalence. For example, many *PRKN* studies have specifically recruited individuals with early-onset PD leaving its contribution to late-onset disease less well understood^10–12^. Similarly, analyses of *GBA1* have frequently focused on select variants rather than comprehensive assessment across the gene^13–15^. Although initiatives such as ROPAD and PD GENEration have expanded genetic testing to larger participant population, ROPAD primarily recruited European individuals^16^, while our previously reported PD GENEration cohort was largely restricted to individuals from the United States^9^. These limitations highlight the need for larger, more diverse cohorts to more comprehensively characterize PD genetics.

In a previous report, we described results from the primary panel of seven PD-related genes (*LRRK2*, *GBA1*, *PRKN*, *SNCA*, *PINK1*, *PARK7*, *VPS35*) in 8,301 PwP in the US based on a backbone of clinical exome sequencing^9^. Since that report, PD GENEration has expanded internationally, with more than 34,000 PwP across 10 countries spanning North, Central and South America, the Caribbean, and Israel completing sequencing^8^. This represents more than a fourfold increase in cohort size, with expanded recruitment and outreach, particularly across Latin America, providing greater geographic diversity of the cohort. The study has also transitioned to a more comprehensive whole genome sequencing (WGS) backbone and added optional panels of additional PD-related genes (n=21) and non PD-related clinically actionable genes (CDC10 Tier 1; n=10)^17^. In keeping with open science principles and to promote broader discovery, participants consent to sharing of de-identified genetic data with the international community through the GP2 platform in collaboration with Accelerating Medicines Partnership Parkinson’s Disease and Related Disorders (AMP-PDRD)^1^.

Here, we expand on the previously published results by reporting updated findings from the cumulative cohort of 34,575 participants that have completed sequencing using the primary seven PD-related genes.

## Methods

### Study design

Complete details of the PD GENEration operational design were previously described^8^. The study is conducted in accordance with the Declaration of Helsinki and approved by the Centralized Institutional Review Board (IRB), Advarra Inc. (Pro00048622), and by local IRBs or ethics committees at select recruiting sites.

### Participant eligibility and enrollment

PD GENEration defines key eligibility criteria as any person with a diagnosis of PD who is 18 years of age or older. Individuals were deemed ineligible if they had a probable diagnosis of an atypical parkinsonian disorder, had undergone a blood transfusion within the previous three months, had an active hematologic malignancy, or had previously undergone a bone marrow transplant. Although beginning with enrollment only within the United States (US), the study expanded internationally, including Argentina, Canada, Chile, Colombia, El Salvador, Dominican Republic, Israel, Mexico, and Peru. Within the US, participants enrolled in-person at a local recruitment site or virtually through nationally recruiting sites^8^. All enrollments outside of the US occurred through local recruitment sites.

Participants provided informed consent in English, Spanish, or Hebrew (in Israel only) to: 1) undergo WGS, 2) receive genetic testing and counseling on the primary panel of seven PD-related genes, and 3) be re-contacted regarding new results or future research opportunities. Participants provided preliminary consent to additional genetic testing, including the 21 PD and parkinsonism-associated genes and/or the CDC10 Tier 1 panel, which was confirmed during the return of the primary panel results. Following consent, a survey captured self-reported demographic information, PD history, and family history of PD.

### DNA collection and genetic testing

Details regarding the methods applied for clinical-exome sequencing were previously described^9^. Briefly, participants (n=15,118) provided either buccal swab or blood samples via venipuncture. Samples were sent to Fulgent Genetics, a CAP/CLIA-certified clinical genetic testing laboratory where DNA was isolated. Libraries targeted the coding exons and splice junctions (±20 bp of canonical exon splice donor) of ∼6,000 genes^18^. Average coverage of >50x was achieved; however, any variant with a quality score <500 was confirmed using Sanger sequencing.

Sequencing method transitioned to WGS in March 2024^8^. Here, participants (n = 19,457) provided blood samples via venipuncture or a Tasso+ blood collection kit. Samples were again sent to Fulgent Genetics and DNA was isolated. Libraries were prepared using a custom hybrid capture enrichment protocol based on TruSeq DNA PCR-free chemistries and sequencing was performed using the Illumina NovaSeq X Plus. Following sequence alignment to the human reference genome (GRCh37), variants were detected in regions of >10x coverage. Per sample, >98% of coding regions and splicing junctions of genes included on the genetic testing panels were sequenced with coverage of at least 10x and 20x, respectively. Variants were called using the customized FPLMv2.0 pipeline.

The seven PD-related genes included on the primary panel were selected based on field consensus of their definitive contribution to PD, as supported by the National Institutes of Health (NIH)-funded Clinical Genome Resource (ClinGen) gene curation framework^19^, and their consistent inclusion on PD genetic panels^20^. These included the autosomal dominant or risk factor genes *GBA1*, *LRRK2*, *SNCA*, and *VPS35*, and the autosomal recessive genes *PARK7*, *PINK1*, and *PRKN* (**Supplemental Table 1**). Variants were identified in coding regions and nearby intronic regions (+/- 200bp). Any variants that did not meet internal quality standards were confirmed by Sanger sequencing. Customized misalignment analysis was performed due to potential *GBA1* pseudogene interference, with long-range PCR completed when potential misalignments were identified^21^. All genes were also evaluated for large deletions and/or duplications (>200kb). However, copy number alterations in regions of genes with significant pseudogene interference, such as copy-neutral rearrangements between *GBA1* and *GBAP1*, may not have been detected. Putative deletions or duplications were confirmed by quantitative PCR or multiplex ligation-dependent probe amplification, unless exceeding an internally validated quality score.

### Variant curation and reporting

Every variant within the reportable region (coding exons plus 20 bp of flanking intronic sequence) was evaluated following American College of Medical Genetics and Genomics (ACMG) and the Association for Molecular Pathology (AMP) sequence variant interpretation guidelines^22^. Only variants classified as pathogenic or likely pathogenic were reported to participants. *GBA1* variants were classified based on their pathogenicity with respect to Gaucher disease. Exception was made for two *GBA1* “risk factor” variants given evidence of association with PD risk and their relevance to precision medicine trial eligibility, including p.Glu365Lys/Glu326Lys since study onset^23^. As of January 2026, the *GBA1* variant p.Thr408Met/Thr369Met was also reported to participants as a “risk factor” variant^24^. For participants enrolled prior to January 2026, p.Thr408Met/Thr369Met was assessed by extracting the variant from the clinical exome or WGS VCF files using a research pipeline for consistent reporting in the presented analysis, but results were not validated by secondary methods nor returned to participants. Notably, single pathogenic, likely pathogenic or risk factor (P/LP/RF) variants identified in the heterozygous state in autosomal recessive genes were still reported to participants due to their potential implications for reproductive risk in relatives and to promote further study into their potential, often disputed, contribution to risk in PD^25, 26^.

### Additional gene panel assessment

All participants enrolled in the WGS backbone study phase could opt into either one or two additional gene panels for further genetic testing, including a panel of 21 additional PD-related genes (**Supplemental Table 1**) and a panel of ten clinically actionable secondary finding genes (CDC10 Tier 1)^17^. Variant calling and curation were performed as described above using the WGS data. Detailed results from these two gene panels will be provided in future publications.

### Defining variant positivity

For the purposes of the analyses presented herein, only participants with homozygous, hemizygous, confirmed compound heterozygous, or potential compound heterozygous variants in at least one autosomal recessive gene or variant(s) of any zygosity in at least one autosomal dominant gene are described as “variant positive”, defined according to the inheritance patterns of each gene that would be considered relevant to PD (**Supplemental Table 1**).

### Statistical analyses

Statistical analyses were performed using R statistical software v4.2.1 in RStudio v2022.07.2.576^27^. Data visualizations were generated using *ggplot2* (v3.2.2)^28^ and *ComplexUpset* (1.3.3)^29^ R packages. Analyses were conducted using an available-case approach with no imputation of missing data. Participants were included in each analysis when data required for that analysis were present. Participants with missing data were excluded only from the corresponding analysis and were not excluded from other analyses for which the required data were available.

Using the variant positivity classification described above, clinical and demographic characteristics of the PwP were compared between variant positive and variant negative participants. Continuous variables were assessed using Wilcoxon rank sum tests and categorical variables were assessed using chi-square analysis apart from dyskinesia and deep brain stimulation (DBS), which were each assessed using a logistic regression adjusted for disease duration. Disease duration was defined as the time in years from reported symptom onset to study enrollment. Similar analyses were performed to compare variant positive and negative participants with variants in the three most implicated genes, *GBA1*, *LRRK2*, and *PRKN* to variant negative individuals. Continuous variables were assessed using Wilcoxon rank sum tests. Categorical variables were compared between groups using Pearson’s chi-square test, except for 2 × 2 contingency tables in which any observed cell count was less than 5, for which Fisher’s exact test was used. Again, dyskinesia and DBS were assessed using logistic regressions adjusted for disease duration.

Gene-specific multivariable logistic regression models were also generated to evaluate associations between clinical and demographic characteristics and variant positivity for each gene. Here, self-reported race/ethnicity were binned into whether the race/ethnicity is commonly underrepresented in research, with those identifying as “white” classified as not underrepresented and those identifying as any other race/ethnicity, namely “American Indian/Alaska Native”, “Asian”, “Black/African American”, “Hispanic/Latino”, “Middle Eastern/North African”, “Native Hawaiian/Pacific Islander”, “multiple”, or “other”, classified as underrepresented. Clinical and demographic characteristics included in each model were participant sex (reference: female), self-reporting as identifying with a race/ethnicity underrepresented in research, self-reporting as being of Ashkenazi Jewish ancestry, first-degree family history of PD, presence of dyskinesia, having undergone DBS, age of symptom onset, and disease duration. All models compared variant positive PwP to those negative for variants in any of the seven primary PD-related genes. Only genes with variants found in 10 or more PwP were assessed. Participants carrying variants in multiple primary PD-related genes were excluded. P-values were derived from the multivariable logistic regression models and adjusted using Bonferroni correction based on the six models performed.

## Results

### Primary PD-related genes

As of September 1, 2026, clinical genetic testing of the seven PD-related genes was completed for 34,575 PwP. Of these, 4,783 (13.8%) were found to carry at least one reportable P/LP/RF variant irrespective of variant zygosity (**Figure 1A**). Reportable variants were found across all genes, with variants in *GBA1* being the most frequent (65.2% of variant carriers, 9.3% of total cohort), followed by *PRKN (*16.5% of variant carriers, 2.4% of total cohort), including both monoallelic and biallelic variants, and *LRRK2* (16.0% of variant carriers, 2.3% of total cohort). All variants in *SNCA* and *VPS35*, as well as the majority of variants in *GBA1* and *LRRK2*, were heterozygous, whereas variants in *PARK7*, *PINK1*, or *PRKN* more frequently included confirmed or potential biallelic findings, including homozygous, compound heterozygous, potential compound heterozygous, and hemizygous variants, consistent with their recessive inheritance pattern (**Figure 1B; Supplemental Table 2**).

**Figure 1.**
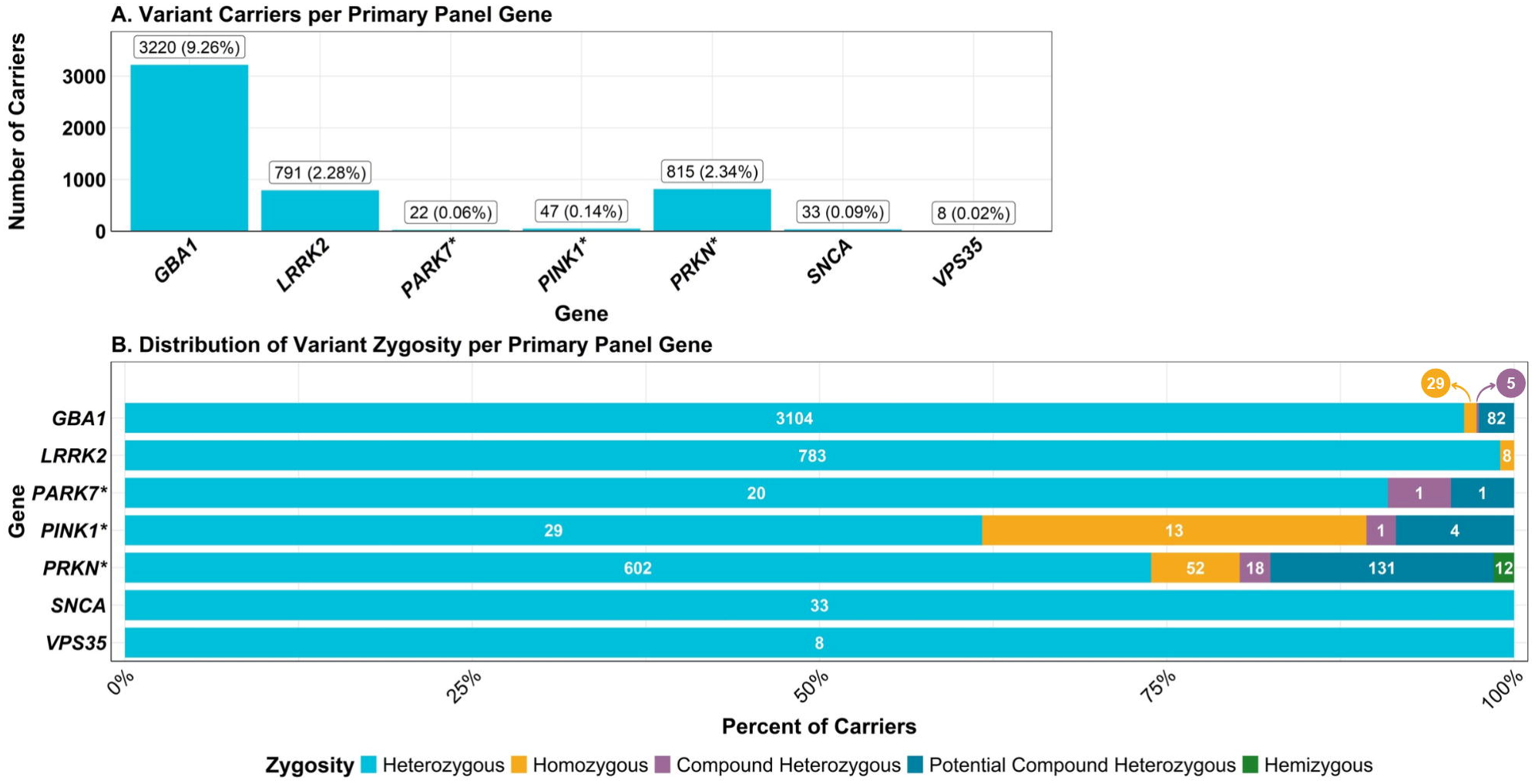
Variants in the primary seven PD-related genes identified in 34,575 people with PD and reported through PD GENEration. **(A)** Genes in which 4,783 PwP enrolled in PD GENEration were found to carry at least one P/LP/RF variant on the primary panel of PD-related genes. All variants were reported back regardless of the variant zygosity. 29,974 PwP did not carry a reportable variant in at least one of the seven primary PD-related genes. Percentages are presented with respect to the total PD GENEration cohort size (n = 34,575). **(B)** Zygosities of all P/LP/RF variants reported back in PD GENEration. Genes that demonstrate an autosomal recessive inheritance pattern with respect to PD are denoted with a *.

Across the 4,783 PwP with at least one P/LP/RF variant in the primary panel of PD-related genes, 279 unique variants were identified (**Supplemental Table 3**). The most commonly identified variant was *GBA1*: c.1093G>A: p.Glu365Lys (n = 1164; 3.4% of total cohort), followed by *LRRK2*: c.6055G>A: p.Gly2019Ser (n = 708; 2.0% of total cohort) and *GBA1*: c.1223C>T: p.Thr408Met (n = 658; 1.9% of total cohort). The distributions of variants identified in the three most frequently implicated genes, namely *GBA1*, *LRRK2*, and *PRKN*, are shown in **Figure 2**.

**Figure 2.**
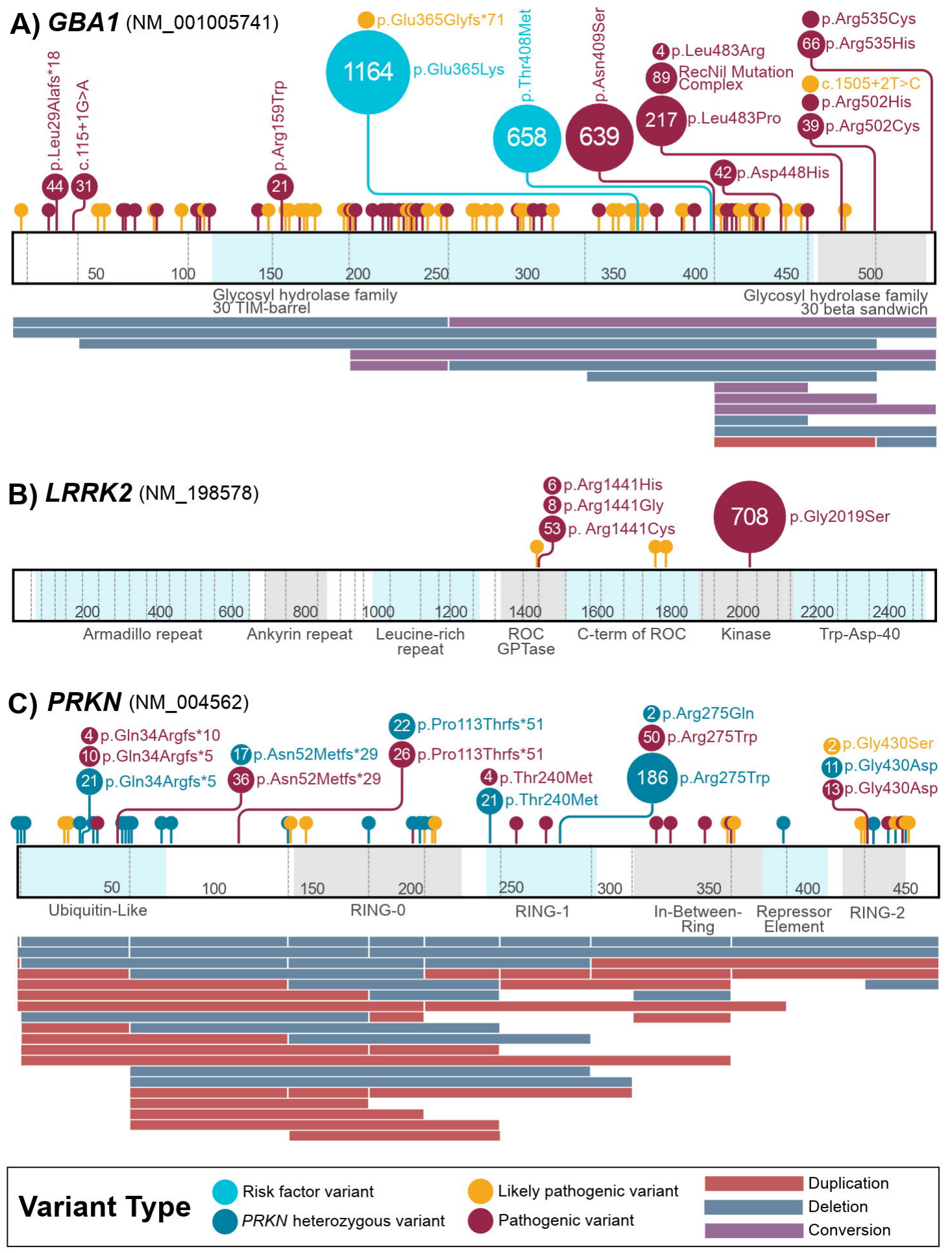
Distributions of variants identified in the three most frequently implicated genes on the primary panel of PD-related genes. Pathogenic, likely pathogenic, or risk factor variants were most commonly identified in and reported to PD GENEration participants in the genes **(A)** *GBA1*, **(B)** *LRRK2*, and **(C)** *PRKN*. The numbers in the circles indicate the variants identified in ≥ 20 PwP. Some PwP carried multiple variants. For each gene schematic, small-scale variants are reported above and copy number variants (colored bars) are reported below the schematic.

### Defining PD-relevant variant positivity

The variant zygosity of each participant was assessed to refine which variants would likely be disease causing or risk factor variants based on each gene’s established inheritance patterns for PD. Of the 4,783 PwP with at least one P/LP/RF variant, 4,076 (11.8% of total cohort) carried variants with zygosity patterns consistent with the established mode of inheritance for at least one of the genes assessed. Specifically, for the autosomal recessive genes, *PARK7*, *PINK1*, and *PRKN,* this included homozygous, hemizygous, or confirmed compound heterozygous variants. For the autosomal dominant genes, *GBA1*, *LRRK2*, *SNCA*, and *VPS35,* variants of any zygosity were included. An additional 136 individuals carried two or more variants of unknown phase in at least one of the autosomal recessive genes. Of these, 101 (74.3%) had early-onset PD (<50 years), compared with 6107 PwP (17.8%) of the total cohort. Given the higher proportion of early-onset PD among individuals with multiple variants of unknown phase in autosomal recessive genes, we hypothesized that the majority likely harbor true biallelic variants. Therefore, for all downstream analyses, individuals that carried confirmed or potential biallelic events in the autosomal recessive genes or variant(s) of any zygosity in the autosomal dominant genes were considered “variant positive”. This approach resulted in a final total of 4,203 variant positive PwP (12.2%) (**Supplemental Table 2**). Of these, 82 PwP (1.9%) were variant positive for more than one gene (**Figure 3**).

**Figure 3.**
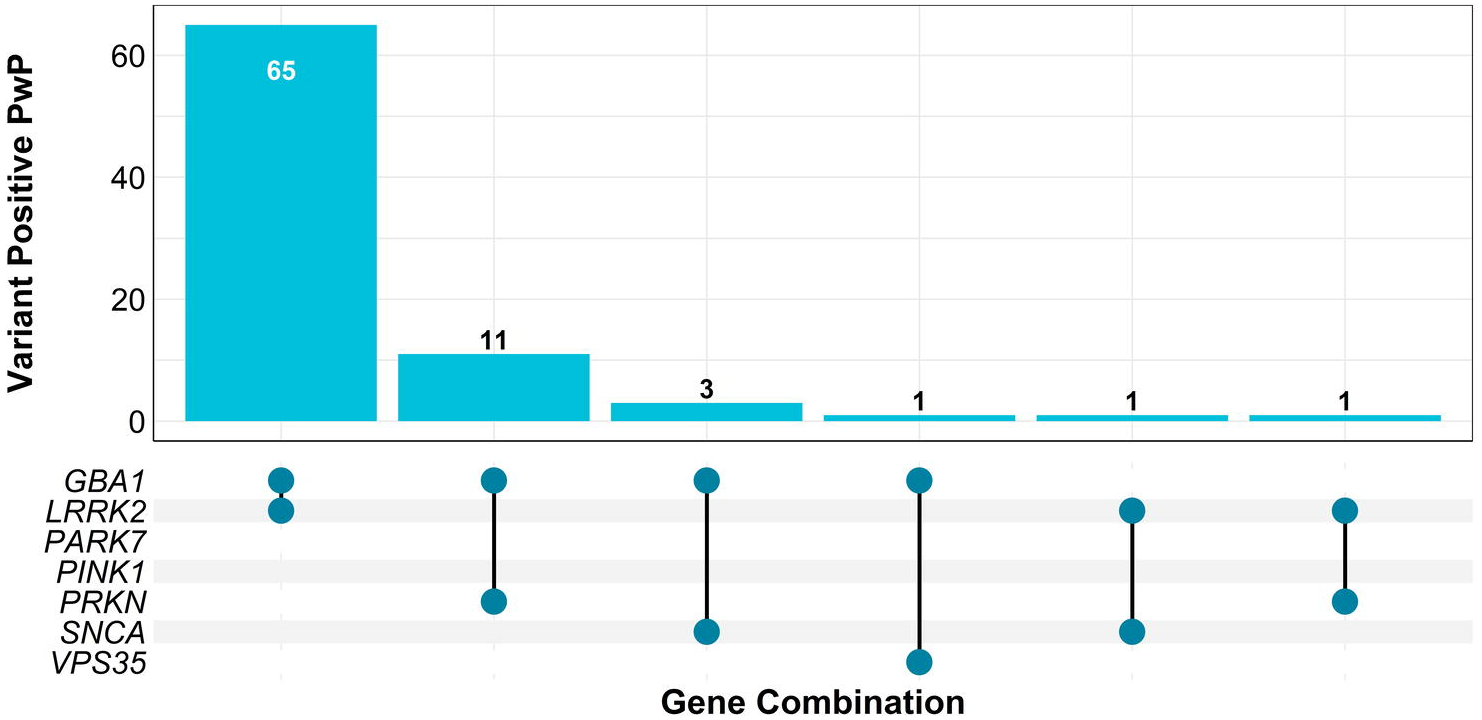
Variant positivity in two or more primary seven PD-related genes. An UpSet plot showing the number of PWP with variants in more than one gene; filled circles denote the genes involved and their combination. Although participants with variants in more than two genes were assessed, no such individuals were identified. Variant positivity depicted is for P/LP/RF of any zygosity in one of the autosomal dominant genes (*GBA1*, *LRRK2*, *SNCA*, *VPS35*) or at least one P/LP/RF homozygous, hemizygous, confirmed compound heterozygous, or potential compound heterozygous variant in one of the autosomal recessive genes (*PARK7*, *PINK1*, *PRKN*).

Using the final variant positivity classification, clinical and demographic characteristics were examined based on variant status with comparison between variant positive and variant negative PwP (**Table 1**). Variant positive PwP displayed significantly different distributions of sex (p < 1.00e-16), with a more balanced ratio of males-to-females amongst variant positive PwP compared to an overrepresentation of males amongst variant negative PwP. Significantly different distributions of self-reported races/ethnicities were also observed (p = 2.18e-12), with a higher proportion of PwP that identified as White amongst those variant positive in comparison to PwP self-identifying as other races/ethnicities historically underrepresented in research.

**Table 1.** Demographics and PD-related history of the participants enrolled in the PD GENEration study based on their variant status with respect to the primary PD-related gene panel.

|  | **Total Cohort** | **Variant Positive** | **Variant Negative** | **P-value** |
|---|---|---|---|---|
| **Total PwP** | 34575 | 4203 (12.2%) | 30372 (87.8%) | - |
| **Sex – Female** | 14025 (40.6%) | 1990 (47.3%) | 12035 (39.6%) | **<1.00e-16** |
| **Age of Onset (mean ± sd)** | 60.4 ± 11.8 yrs | 57.4 ± 12.6 yrs | 60.8 ± 11.7 yrs | **<1.00e-16** |
| **Early Onset (<50 yrs)** | 6107 (17.8%) | 1022 (24.5%) | 5085 (16.9%) | **<1.00e-16** |
| **Age of Diagnosis (mean ± sd)** | 62.6 ± 11.2 yrs | 59.7 ± 11.9 yrs | 63.0 ± 11.0 yrs | **<1.00e-16** |
| **Disease Duration (mean ± sd)** | 6.9 ± 6.7 yrs | 4.7 ± 7.3 yrs | 6.9 ± 6.7 | **2.34e-04** |
| **Self-Reported Race/Ethnicity** | - | - | - | **2.18e-12** |
| American Indian/Alaska Native | 101 (0.3%) | 5 (0.1%) | 96 (0.3%) | - |
| Asian | 1265 (3.8%) | 86 (2.1%) | 1179 (4.0%) | - |
| Black/African American | 834 (2.5%) | 65 (1.6%) | 769 (2.6%) | - |
| Hispanic/Latino | 4676 (14.0%) | 495 (12.3%) | 4181 (14.2%) | - |
| Middle Eastern/North African | 56 (0.2%) | 8 (0.2%) | 48 (0.2%) | - |
| Native Hawaiian/Pacific Islander | 49 (0.1%) | 7 (0.2%) | 42 (0.1%) | - |
| White | 25966 (77.5%) | 3290 (81.9%) | 22676 (76.9%) | - |
| Multiple | 284 (0.8%) | 28 (0.7%) | 256 (0.9%) | - |
| Other | 80 (0.2%) | 13 (0.3%) | 67 (0.2%) | - |
| **Self-Reported Ashkenazi Jewish Ancestry** | 3468 (11.4%) | 849 (23.1%) | 2619 (9.8%) | **<1.00e-16** |
| **Self-Reported Basque Ancestry** | 265 (0.9%) | 28 (0.8%) | 237 (0.9%) | 5.08e-01 |
| **Self-Reported Berber Ancestry** | 56 (0.2%) | 6 (0.2%) | 50 (0.2%) | 1.00e-00 |
| **Dyskinesia<sup>a</sup>** | 11183 (34.9%) | 1463 (38.0%) | 9720 (34.5%) | **1.12e-03** |
| **Deep Brain Stimulation<sup>a</sup>** | 2726 (8.0%) | 417 (10.0%) | 2309 (7.7%) | **4.08e-04** |
| **Family History of PD<sup>b</sup>** | 6707 (20.1%) | 1124 (27.8%) | 5583 (19.0%) | **<1.00e-16** |

Variant positive PwP were considered those that carried at least one P/LP/RF variant in one of the autosomal dominant genes on the primary PD-related gene panel (*GBA1*, *LRRK2*, *SNCA*, *VPS35*) or at least one P/LP/RF homozygous, hemizygous, confirmed compound heterozygous, or potential compound heterozygous variant in one of the autosomal recessive genes on the primary PD-related gene panel (*PARK7*, *PINK1*, *PRKN*). Disease duration was defined as the time in years from reported symptom onset to study enrollment.
**<sup>a</sup>**Continuous variables were assessed using Wilcoxon rank sum tests and categorical variables were assessed using chi-square analysis with the exception of dyskinesia and deep brain stimulation, which were individually assessed using a logistic regression adjusted for disease duration.
<sup>b</sup>Family history was defined using first-degree family members only, including biological mother, father, sibling(s), or child(ren).

Unsurprisingly, the proportion of individuals that reported being of Ashkenazi Jewish ancestry was also significantly higher among variant positive PwP than variant negative (23.1% vs. 9.8%, respectively, p < 1.00e-16).

Variant positive individuals displayed significantly lower mean age of symptom onset (p < 1.00e-16), lower mean age of diagnosis (p < 1.00e-16), higher rates of dyskinesia (p = 1.12e-03, adjusted for disease duration), higher rates of having undergone DBS (p = 4.08e-04, adjusted for disease duration), and higher rates of a first-degree family history of PD (p < 1.00e-16) than variant negative PwP.

### Gene-specific clinical associations

Gene-specific multivariable logistic regression models were then used to identify whether clinical and demographic profiles differed between variant positive PwP and variant negative PwP (**Figure 4**). Consistent with previous work, Ashkenazi Jewish ancestry was associated with a significantly increased odds of variant positivity in *GBA1* with 13.7% variant positivity for *GBA1* in PwP who identified as Ashkenazi Jewish compared to 8.5% variant positivity in those that did not (OR = 2.08 [1.86-2.32], p_Bonf._ < 1.00e-16). Ashkenazi Jewish ancestry was also significantly associated with variant positivity in *LRRK2* with 9.8% variant positivity for *LRRK2* in PwP who identified as Ashkenazi Jewish compared to 1.2% in those that did not (OR = 11.41 [9.65-13.49], p_Bonf._ < 1.00e-16). Further, those who identified as a race/ethnicity considered underrepresented in research had significantly increased odds of variant positivity in *LRRK2* (OR = 1.67 [1.39-2.00], p_Bonf._ = 2.11e-07), likely driven by the 2.8% of PwP who identified as Hispanic/Latino who were variant positive in *LRRK2* in comparison to the 1.9% of PwP who identified as White (**Figure 4A**). Similarly, identifying as a race/ethnicity considered underrepresented in research resulted in a significantly increased odds of variant positivity in *PINK1* (7.90 [2.63-29.61], p_Bonf._ = 3.63e-03), although here likely driven by the 10.2% (n=5) of PwP who identified as Native Hawaiian/Pacific Islander who were *PINK1-*variant positive in comparison to the 0.02% (n=4) of PwP who identified as White.

**Figure 4.**
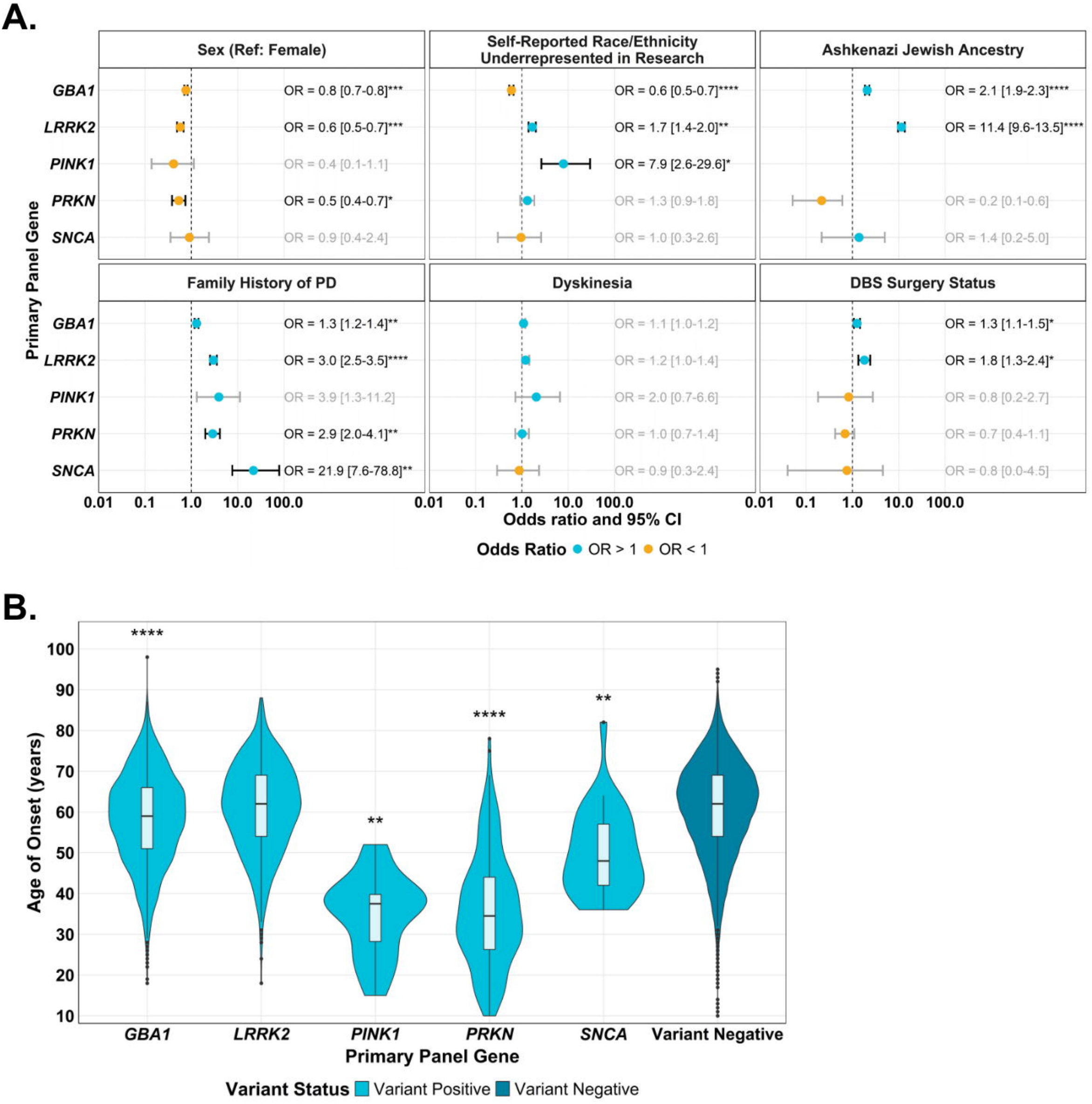
Clinical and demographic profiles associated with gene-specific variant positivity in the primary seven PD-related genes. **(A)** Forest plots showing adjusted odds ratios (ORs) and 95% confidence intervals (CIs) from gene-specific multivariable logistic regression models evaluating associations between clinical and demographic characteristics and variant positivity for each gene. **(B)** Violin plots showing the distribution of age at symptom onset by gene-specific variant status. Variant positive PwP were considered those that carried at least oneP/LP/RF variant in one of the autosomal dominant genes on the primary PD-related gene panel (*GBA1*, *LRRK2*, *SNCA*, *VPS35*) or at least one P/LP/RF homozygous, hemizygous, confirmed compound heterozygous, or potential compound heterozygous variant in one of the autosomal recessive genes on the primary PD-related gene panel (*PARK7*, *PINK1*, *PRKN*). All models compared variant positive PwP to those negative for variants in any of the seven primary PD-related genes. Only genes with ≥ 10 variant positive PwP were included in the analysis. Participants carrying variants in multiple genes were excluded from these analyses. P-values were derived from the multivariable logistic regression models and were adjusted using Bonferroni correction based on the six models performed. *PBonf. < 5.0e-02; **PBonf. < 5.0e-04; ***PBonf. < 5.0e-08; ****PBonf. < 5.0e-16.

As anticipated, a positive first degree family history of PD was associated with significantly increased odds of variant positivity in *GBA1* (OR = 1.29 [1.17-1.43], p_Bonf._ = 1.20e-06), *LRRK2* (OR = 2.99 [12.53-3.54], p_Bonf._ < 1.00e-16), *PRKN* (OR = 2.88 [2.00-4.13], p_Bonf._ = 5.79e-08), and *SNCA* (OR = 21.89 [7.64-78.84], p_Bonf._ = 6.16e-07; **Figure 4A**). Variant positivity was associated with earlier age at symptom onset for *GBA1* (x = 58.2 yrs , P_Bonf._ < 1.00e-16), *PINK1* (x = 34.8 yrs , P_Bonf._ = 1.07e-07), *PRKN* (x = 35.9 yrs , P_Bonf._ < 1.00e-16), and *SNCA* (x = 50.0 yrs , P_Bonf._ = 2.13e-07) compared with the variant negative PwP (x = 60.8 yrs) (**Figure 4B**). Yet, individuals who had previously undergone DBS were significantly more likely to be variant positive in *GBA1* or *LRRK2* than to be variant negative (OR = 1.26 [1.08-1.46], p_Bonf._ = 1.81e-02 and OR = 1.82 [1.34-2.42], p_Bonf._ = 5.23e-04, respectively) (**Figure 4A**). Notably, too few individuals were variant positive in *PARK7* (n = 2) and *VPS35* (n = 7) to perform the analyses following the exclusion of individuals variant positive for multiple genes. Participant clinical and demographic characteristics based on variant status for the three most implicated genes, *GBA1*, *LRRK2*, and *PRKN*, are presented in **Table 2**.

**Table 2.**
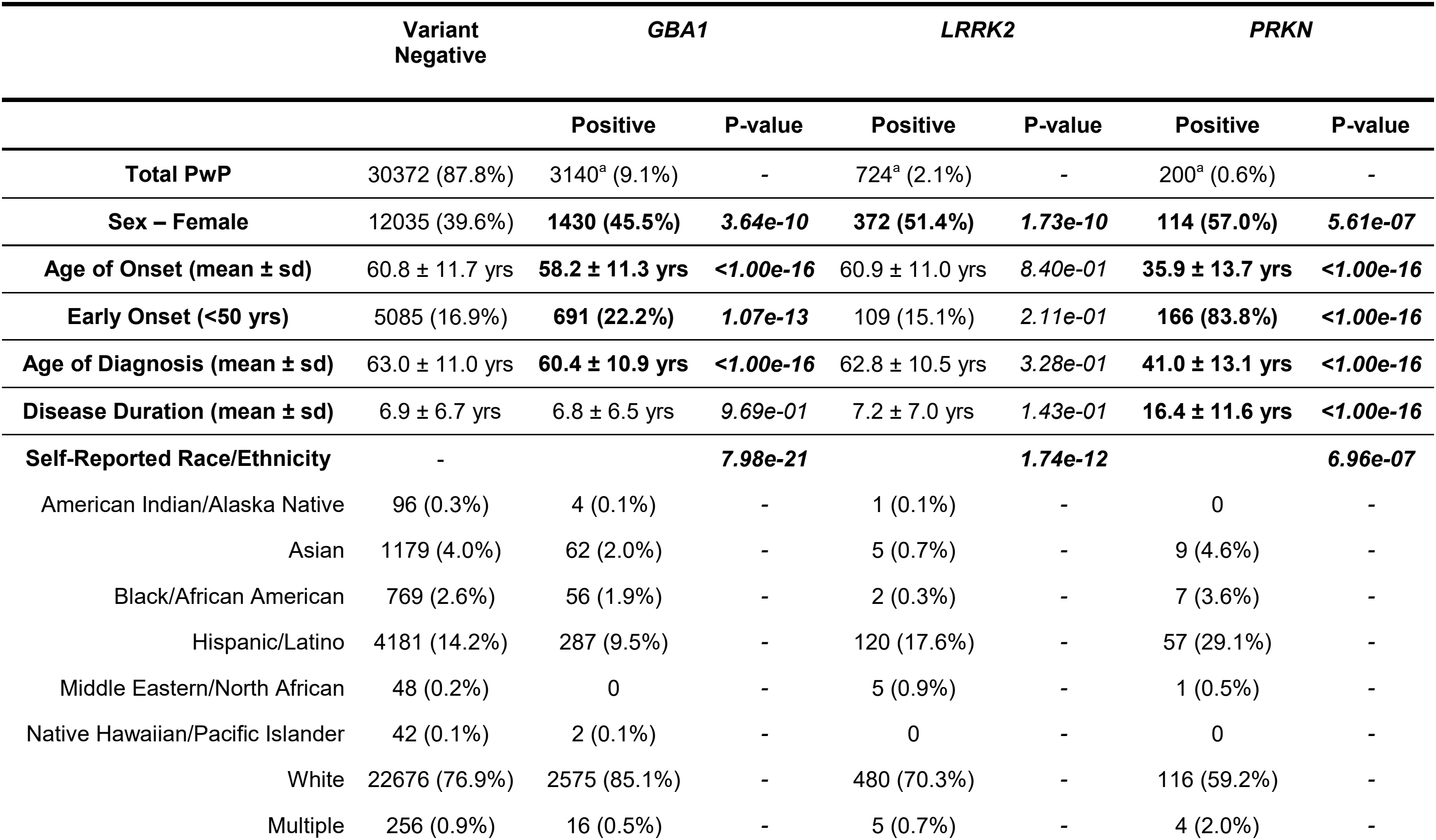
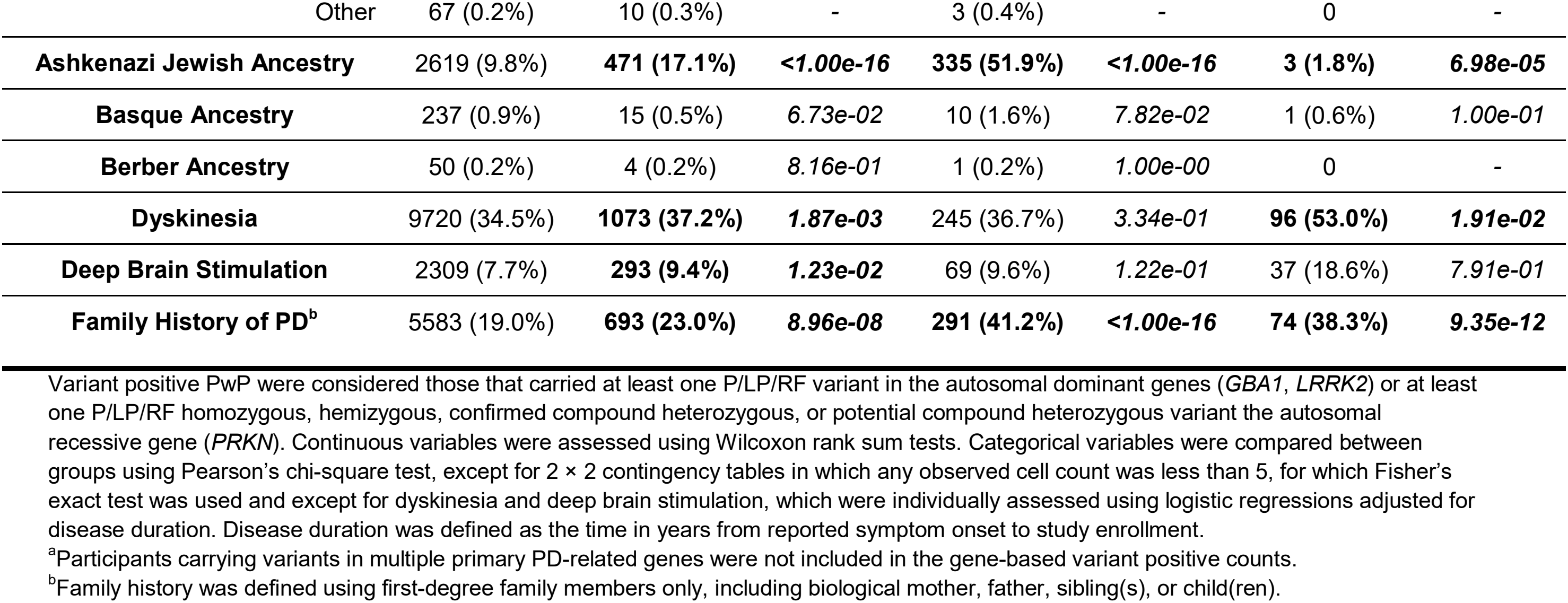
Demographics and PD-related history of the participants enrolled in the PD GENEration study based on their variant status with respect to the three most frequently implicated genes on the primary PD-related gene panel.

Similar gene-specific multivariable logistic regression models were performed to determine whether carrier status of single heterozygous variants in the autosomal recessive genes, *PARK7*, *PINK1*, or *PRKN*, were associated with distinct clinical or demographic profiles (**Supplemental Figure 1**). No significant associations were identified, except for PwP identifying as being of Ashkenazi Jewish ancestry having reduced odds of carrying heterozygous *PRKN* variants (OR = 0.29 [0.16-0.47], p_Bonf._ = 1.32e-05).

## Discussion

We report the clinical genetic results from the PD GENEration study for 34,575 PwP, all of whom completed genetic testing with the primary panel of seven PD-related genes prior to September 2026. This represents more than a four-fold expansion of our previous report of 8,301 PwP in 2024^9^, and the largest report of clinical genetic testing results to date in PD in which findings were returned to all study participants.

Among the 34,575 PwP assessed, 12.2% tested positive for at least one P/LP/RF variant of appropriate zygosity to be disease causing or PD-relevant when inheritance patterns of the genes were taken into consideration. The majority of variant-positive PwP harbored P/LP/RF variants in *GBA1* (n=3,220) and *LRRK2* (n=791). Despite increasing representation to an international cohort, positivity rates for these genes remain relatively unchanged compared to when testing was primarily performed only in the US (*GBA1* 9.3% presently versus 7.9% previously; *LRRK2:* 2.3% presently versus 2.4% previously)^9^. With testing introduced in additional countries, including seven in Latin America, the inclusion of underrepresented populations has increased substantially since our initial report, from 14.5% to 22.5%^9^. While this has yielded relatively stable rates of per-gene variant positivity, our established collaborative relationship with GP2 and sharing of our genomic data via AMP-PDRD will facilitate the amalgamation of diverse cohorts, enabling large-scale genetic discovery in PD across populations^30^. This may identify additional clinically reportable variants, including in underrepresented ancestries, and expand the number of participants who are able to receive a genetic explanation for their disease.

We also observed that 73.9% of the PwP who carried P/LP variants in *PRKN* had only a single heterozygous variant, rather than biallelic variants or two or more variants of unknown phase. The contributions of heterozygous variants in *PRKN* to PD pathogenicity remain debated^25, 26, 31–33^. In our analyses of clinical and demographic profiles, participants with biallelic variants or two or more variants of unknown phase in *PRKN* were less likely to be male, were more likely to report a first-degree family history of PD and had a lower age of symptom onset than non-carriers. In contrast, no significant differences were observed among heterozygous carriers when compared to variant non-carriers. While the clinical significance of heterozygous *PRKN* variants in PD needs further study, our findings align with results of recent large-scale analyses that suggest a lack of significant association between these variants and PD^31–33^. PD GENEration and its return of results pipeline are aimed to facilitate precision medicine trials^34–36^. *LRRK2* and *GBA1* are the two genes for which efforts are most advanced, and multiple clinical trials have concluded or are ongoing targeting their metabolic pathways^3–7^. Considering the number of carriers identified in the PD GENEration cohort, it is not surprising that *GBA1*-targeted trials, most recently the Bial trial^6^, have been able to recruit efficiently; however, *LRRK2*-related trials may face greater challenges due to the lower carrier frequencies. Our findings also suggest that efforts targeting select populations to expand enrollment will not result in exponential increases in eligible participants. For example, although *LRRK2* positivity was higher among PwP of Ashkenazi Jewish and Basque ancestry (10.7% in Ashkenazi Jewish PwP and 4.2% in Basque PwP compared to 1.1% in all others), a majority of the identified *LRRK2* carriers (52.1%) would be missed if only testing these populations, including 46.5% of individuals that were found to carry p.Gly2019Ser^37^. Beyond ancestry-based differences, we also observed geographic variation in *LRRK2* positivity, with Israel having the highest positivity (7.5%), followed by Chile (4.7%) and then the US (2.0%). These findings highlight the potential value of expanding clinical trials to regions beyond those traditionally prioritized. Yet, stringent eligibility criteria, lack of community education around trial participation, and limited access to broad and accessible genetic testing may also hinder trial success. Ultimately, while large-scale initiatives such as PD GENEration demonstrate the value of clinical genetic testing in PD, broader access to precision medicine trials will require genetic testing to become routinely available to PwP. Achieving this will likely require changes in healthcare policy and reimbursement frameworks to support equitable access to genetic testing beyond individual research initiatives.

Along with supporting enrollment for genetic-based clinical trials, PD GENEration may provide participants with an opportunity to gain insight into potential contributors to their disease, including factors that may influence presentation and progression. Here, both *LRRK2* and *GBA1* pathogenic variant carriers were overrepresented among the PwP who had undergone DBS. While DBS has been reported to provide positive outcomes for those carrying variants in *LRRK2*^38^, the observation of an overrepresentation of *GBA1* variant-positive PwP having undergone DBS surgery is notable. The overrepresentation may stem from the previously documented faster motor progression among *GBA1* carriers^39^, which may lead to the greater need for symptomatic relief. Yet, there is ongoing scientific debate over the role of DBS for *GBA1* carriers due to concerns about more rapid cognitive decline after surgery^40–42^. Because PD GENEration captures both genetic status and DBS history in a large cohort, it offers an opportunity to examine how genetics relates to DBS use, both on the individual PwP level^43^ and to fill the need for systematic study^44^. Beyond potential to inform clinical care, the more than 34,000 PwP that have completed genetic testing through PD GENEration reflects substantial patient interest in learning their genetic status.

While PD GENEration represents the largest international cohort of PwP who have undergone clinical genetic testing and return of results and includes the greatest number of participants from populations historically underrepresented in research for such an effort, limitations remain. Despite striving to increase the diversity of populations included in the study, the cohort remains predominantly composed of participants self-identifying as white. This may limit the generalizability of our findings to broader populations and the potential for novel discovery of genetic factors influencing PD risk. Additionally, although PD GENEration did not have formal enrollment criteria based on family history, age at onset, or ancestry, participant recruitment may have been influenced by site-specific referral practices favoring PwP with clinical characteristics commonly associated with genetic positivity. However, positivity rates were relatively consistent across sites given the populations, suggesting that any such enrichment was unlikely to have substantially influenced the overall findings. A further limitation is that variant phases could not be resolved for several participants, constraining the ability to determine whether instances of multiple variants identified in autosomal recessive genes represented true compound heterozygotes. We also recognize that our clinical genetic testing approach largely limits return of results to the confines of the ACMG/AMP variant interpretation standards and guidelines (PMID: 25741868). Although we have chosen to include two *GBA1* variants reported as risk factors that do not otherwise meet criteria to be classified as P/LP, other suggested RF variants such as *LRRK2* p.Arg1628Pro and *LRRK2* p.Gly2385Arg were not evaluated in this analysis^45–48^. Similarly, variants of uncertain significance are not returned to participants and were not evaluated but do represent an important area of future research. Despite these limitations, the use of clinical-grade testing approaches provides a consistent framework for variant curation and reporting, allowing for cohort characterization using established genetic testing criteria that can be applied to other efforts. Finally, the present report is limited to results from the primary panel of seven PD-related genes. Although additional PD-related genes were also assessed through a secondary panel offered to participants in the WGS phase of the study, these results are not presented here and will instead be presented in a future publication.

In concordance with previous findings, PD GENEration’s large, international cohort of 34,575 PwP demonstrated a PD-relevant variant positivity rate of 12.2% based on the primary panel of PD-related genes. Beyond estimating the frequency of PD-relevant genetic variants, the scale and characterization of the PD GENEration cohort provide an opportunity to examine how genetic information may inform clinical care, including considerations regarding DBS and precision medicine clinical trials. The participation of more than 34,000 PwP also reflects substantial interest in learning about their genetic status and receiving genetic results. Our findings support continued efforts to expand equitable access to clinical genetic testing in PD, and our continued collaboration with GP2 and sharing of genomic data will facilitate research and further advance our understanding of genetic forms of PD.

## Supporting information

The Parkinson's Foundation PD GENEration Study

## Acknowledgements

The Parkinson’s Foundation PD GENEration study is a flagship initiative of the Parkinson’s Foundation in partnership with the Global Parkinson’s Genetics Program (GP2), a resource program of the Aligning Science Across Parkinson’s (ASAP) initiative. Additional financial and in-kind support comes from the Parkinson’s community – industry partners, nonprofit organizations, and individuals whose lives have been touched by Parkinson’s. For up-to-date information on the study, visit https://www.parkinson.org/pdgeneration. The Parkinson’s Foundation and the PD GENEration authors are indebted to the support, interest, and participation of those living with Parkinson’s disease without which this study would not be possible.

## CRediT Author Contributions

Conceptualization: Allison A. Dilliott, Kamalini Ghosh Galvelis, Lola Cook, Tatiana Foroud, Anne Hall, Karen Marder, Ignacio Mata, Niccolò E. Mencacci, Anna Naito, Martha Nance, John Poma, Ruth B. Schneider, Michael A. Schwarzschild, Tanya Simuni, Jennifer Verbrugge, Anne-Marie Wills, Cornelis Blauwendraat, Andrew B. Singleton, James C. Beck, Roy N. Alcalay, The Parkinson’s Foundation PD GENEration Study

Methodology: Allison A. Dilliott, Kamalini Ghosh Galvelis, Megan Dini, Nicola Bothwick, Rebeca De León, Sarah Osborne, Maximilian G. Thom, Lola Cook, Tatiana Foroud, Anne Hall, Laura Heathers, Sarah Woody Lawrence, Karen Marder, Ignacio Mata, Niccolò E. Mencacci, Anna Naito, Martha Nance, John Poma, Ruth B. Schneider, Michael A. Schwarzschild, Tanya Simuni, Jennifer Verbrugge, Anne-Marie Wills, Yun Lu, Cornelis Blauwendraat, Andrew B. Singleton, James C. Beck, Roy N. Alcalay, The Parkinson’s Foundation PD GENEration Study Software: Allison A. Dilliott, Maximilian G. Thom

Data curation: Allison A. Dilliott, Lark Caboy, Maximilian G. Thom, Geetu Vij, Hanlin Gao Investigation: Allison A. Dilliott, Kamalini Ghosh Galvelis, Lark Caboy, Megan Dini, Nicola Bothwick, Rebeca De León, Sarah Osborne, Maximilian G. Thom, Ignacio Azcarate, Anny Coral-Zambrano, Kirby Doshier, Megan Finke, Melissa Nicewaner, Joshua Ruffner, Addison Yake, Lola Cook, Tatiana Foroud, Laura Heathers, Sarah Woody Lawrence, Niccolò E.

Mencacci, Martha Nance, Ruth B. Schneider, Michael A. Schwarzschild, Tanya Simuni, Jennifer Verbrugge, Anne-Marie Wills, Yun Lu, Roy N. Alcalay, The Parkinson’s Foundation PD GENEration Study

Formal analysis: Allison A. Dilliott, Maximilian G. Thom

Supervision: Kamalini Ghosh Galvelis, James C. Beck, Roy N. Alcalay

Funding acquisition: Kamalini Ghosh Galvelis, James C. Beck, Roy N. Alcalay, The Parkinson’s Foundation PD GENEration Study

Visualization: Allison A. Dilliott, Lark Caboy

Project administration: Allison A. Dilliott, Kamalini Ghosh Galvelis, Megan Dini, Nicola Bothwick, Rebeca De León, Sarah Osborne, Maximilian G. Thom, Laura Heathers, Sarah Woody Lawrence, Anna Naito, Yun Lu, Deion Anunciacion, Erica Trinh, The Parkinson’s Foundation PD GENEration Study

Resources: Sarah Woody Lawrence, Yun Lu, Geetu Vij, Hanlin Gao, Cornelis Blauwendraat, Andrew B. Singleton, James C. Beck, Roy N. Alcalay, The Parkinson’s Foundation PD GENEration Study

Writing -original draft: Allison A. Dilliott, Kamalini Ghosh Galvelis, Kirby Doshier, Lola Cook, Ruth B. Schneider, James C. Beck, Roy N. Alcalay

Writing -review & editing: All authors

The full banner authorship of the Parkinson’s Foundation PD GENEration Study is provided in the Supplementary Materials.

## Data Availability

The datasets generated through the PD GENEration study are made available through the Global Parkinson’s Genetics Program (GP2). Open-access requires researchers to obtain Tier 2 access through the Accelerating Medicines Partnership Parkinson’s Disease and Related Disorders (AMP-PDRD) platform and to complete the GP2 General Data Protection Regulation (GDPR) policy governed sample request process.

