## Supplemental for "Clinical Genetic Testing in Parkinson’s Disease: Update from 34,575 PD GENEration Participants"

**Supplemental Table 1. Genes included on the PD GENEration primary and additional gene panels offered to participants sequenced using the WGS backbone.**

| PD GENEration Gene Panel | Gene | Disease Association | Inheritance Pattern |
| --- | --- | --- | --- |
| **Primary PD Gene Panel (n = 7 genes)** | *GBA1* | PD | RF |
| | *LRRK2* | PD | AD |
| | *PARK7* | Early onset PD | AR |
| | *PINK1* | Early onset PD | AR |
| | *PRKN* | Juvenile/early onset PD | AR |
| | *SNCA* | PD | AD |
| | *VPS35* | PD | AD |
| **Additional PD Gene Panel (n = 21 genes)** | *ATP13A2* | Kufor-Rakeb syndrome | AR |
| | *ATP1A3* | Dystonia with parkinsonism | AD |
| | *ATP7B* | Wilson disease | AR |
| | *CHCHD2* | PD | AD |
| | *DCTN1* | Perry syndrome | AD |
| | *DNAJC6* | Juvenile/early onset PD | AR |
| | *FBXO7* | Early onset PD | AR |
| | *GCH1* | Dystonia with parkinsonism | AD |
| | *GRN* | Frontotemporal dementia with or without parkinsonism | AD |
| | *MAPT* | Frontotemporal dementia with or without parkinsonism | AD |
| | *PLA2G6* | PD | AR |
| | *POLG* | Progressive external ophthalmoplegia | AR |
| | *PTRHD1* | Neurodevelopmental disorder with young-onset PD | AR |
| | *RAB32* | Late-onset PD | AD |
| | *RAB39B* | Waisman syndrome | XL |
| | *SLC6A3* | Juvenile-onset dystonia with parkinsonism | AR |
| | *SYNJ1* | Early onset PD | AR |
| | *TBK1* | Parkinsonian-pyramidal syndrome; Frontotemporal dementia/amyotrophic lateral sclerosis with or without parkinsonism | AD |
| | *TH* | Segawa syndrome with parkinsonism | AR |
| | *VCP* | Frontotemporal dementia/amyotrophic lateral sclerosis with or without parkinsonism | AD |
| | *VPS13C* | Early onset PD | AR |

Abbreviations: AD, autosomal dominant; AR, autosomal recessive; PD, Parkinson’s disease; RF, risk factor; XL, X-linked.

**Supplemental Table 2. Variants in the primary Parkinson’s disease (PD)-related genes identified in PwP and reported through PD GENEration.**

| PD GENEration Gene Panel | Gene | Total Carriers | Heterozygous | Homozygous | Potential Compound Heterozygous | Compound Heterozygous | Hemizygous | Mosaic | Total “Variant Positive” |
|---|---|---|---|---|---|---|---|---|---|
| **Primary PD 7 Gene Panel (n = 34,575 PwP sequenced)** | *GBA1* | 3220 | 3104 | 29 | 82 | 5 | | | 3220 |
| | *LRRK2* | 791 | 783 | 8 | | | | | 791 |
| | *PARK7** | 22 | 20 | | 1 | 1 | | | 2 |
| | *PINK1** | 47 | 29 | 13 | 4 | 1 | | | 18 |
| | *PRKN** | 815 | 602 | 52 | 131 | 18 | 12 | | 213 |
| | *SNCA* | 33 | 33 | | | | | | 33 |
| | *VPS35* | 8 | 8 | | | | | | 8 |

Genetic testing with the primary PD-related gene panel was completed for 34,575 PwP. Variants were curated based on the American College of Medical Genetics and Genomics (ACMG) and the Association for Molecular Pathology (AMP) standards and guidelines for variant interpretation and only those considered pathogenic, likely pathogenic, or risk factors (P/LP/RF) were reported back to participants. While all variants were reported back to the PwP regardless of the variant zygosity, “PD-relevant variant positivity” here was defined as carrying at least one P/LP/RF variant of any zygosity for the autosomal dominant genes or carrying at least one P/LP/RF homozygous, hemizygous, confirmed compound heterozygous, or potential compound heterozygous variant for the autosomal recessive genes. Some participants carried variants in multiple genes. Genes that demonstrate an autosomal recessive inheritance pattern with respect to PD are denoted with a *. Empty, gray cells indicate no variant carriers of that zygosity were identified in the respective gene.

Abbreviations: PwP, people with Parkinson’s disease.

**Supplemental Table 3. All pathogenic, likely pathogenic, or risk factors (P/LP/RF) variants identified in the PD GENEration cohort (n = 34,575) and reported back to participants from the primary panel of seven Parkinson’s disease (PD)-related genes.** Variant counts based per zygosity type, variant allele frequencies, and variant classifications based on the American College of Medical Genetics and Genomics (ACMG) and the Association for Molecular Pathology (AMP) standards and guidelines for variant classification applied by Fulgent Genetics are displayed.
[*Please see: “Dilliott et al._2026_Supplemental Table 3.xlsx”*]

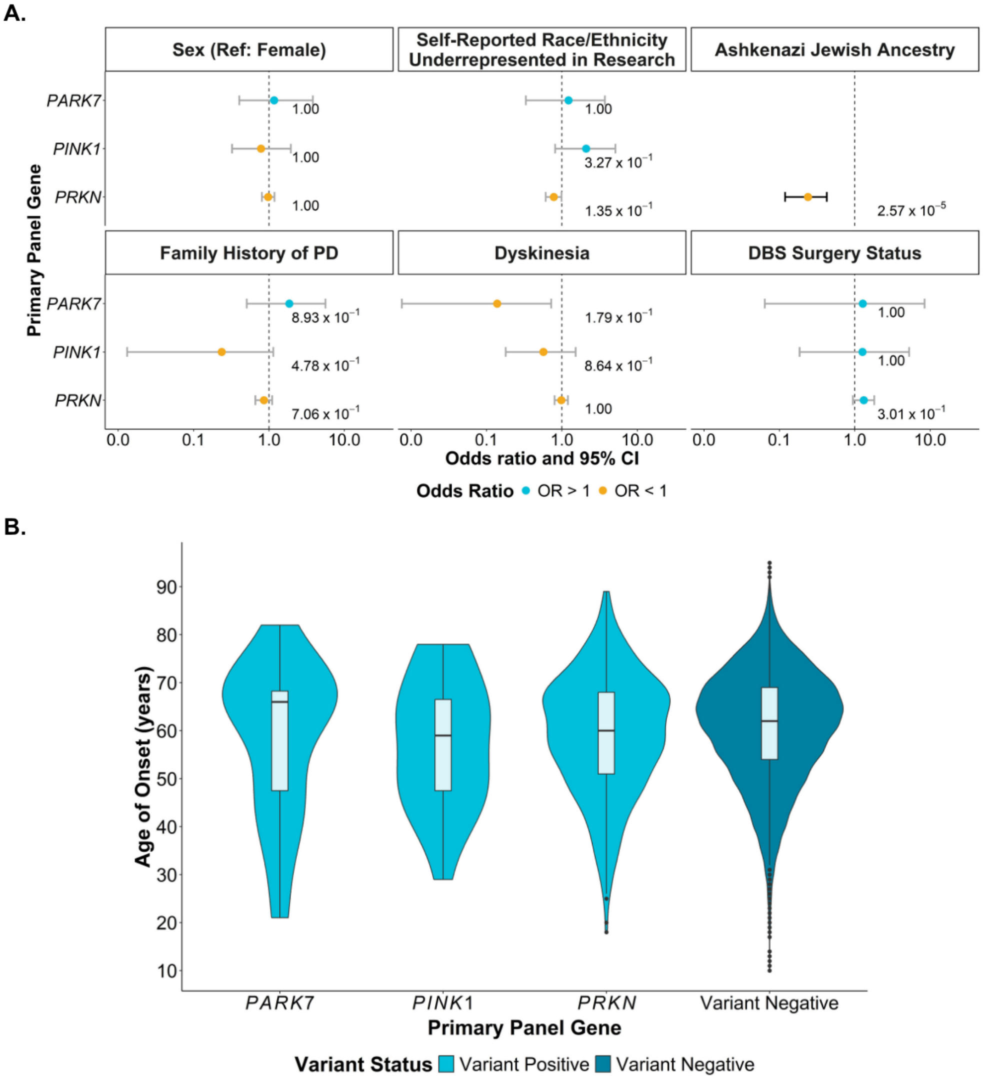


**Supplemental Figure 1. Clinical and demographic profiles associated with gene-specific variant carrier status in the autosomal recessive primary Parkinson’s disease (PD)-related genes. (A)** Association analyses were performed using Forest plots showing adjusted odds ratios (ORs) and 95% confidence intervals (CIs) from gene-specific multivariable logistic regression models evaluating associations between clinical and demographic characteristics and carrier status for each autosomal recessive gene. **(B)** Violin plots showing the distribution of age at symptom onset by gene-specific variant carrier status. Variant carriers were considered those that carried one heterozygous pathogenic, likely pathogenic, or risk factors (P/LP/RF) variant in one of the autosomal recessive genes on the primary PD-related gene panel (*PARK7*, *PINK1*, *PRKN*). All models compared variant carrier people with PD (PwP) to those negative for variants in any of the seven primary PD-related genes. Only genes with ≥10 PwP considered variant carriers were included in the analysis. Participants carrying variants in multiple primary PD-related genes were excluded from these analyses. P-values were derived from the multivariable logistic regression models and adjusted using Bonferroni correction based on the six models performed.
